# Genetic perturbation of interleukin-6 signaling pathways and cancer risk

**DOI:** 10.64898/2026.11.29.26369216

**Authors:** George Richenberg, Emmanouil Bouras, Panagiotis Zangas, Marios K. Georgakis, Marc J. Gunter, James W. Yarmolinsky

## Abstract

Secondary analyses of CANTOS revealed that interleukin-1B inhibition reduced plasma IL-6 levels and lung cancer incidence. However, whether direct inhibition of IL-6 signaling affects cancer risk remains unclear. We constructed genetic instruments proxying downregulated IL-6 and IL-6 receptor (IL-6R) signaling through Bayesian colocalization and estimated their effects on risk of 12 cancers in 441,110 cases and up to 4,308,199 controls using *cis*-Mendelian randomization. Downregulated IL-6 signaling and lung cancer shared an underlying causal genetic variant at the *IL6* locus (78.6% posterior probability of colocalization), with an 81% (53-92%, P=3.20x10^-4^) reduced risk of lung cancer per unit decrease in natural log-transformed CRP, a downstream marker of IL-6 activity. Downregulated IL-6R signaling was not associated with lung cancer risk and we found no evidence of association of either IL-6 signaling pathway with 11 other cancer sites evaluated. These findings provide human genetic evidence that pharmacological IL-6 inhibition could reduce lung cancer risk.

## Main

Interleukin-6 (IL-6) is a pleiotropic cytokine that acts as a pivotal mediator between chronic inflammation and cancer initiation^1-3^. IL-6 signals through classical signaling, in which IL-6 binds to membrane-bound IL-6 receptor (mbIL-6R), cluster signaling whereby mbIL-6-IL-6R complexes bind to neighboring cells and trans signaling, which involves binding to soluble IL-6R (sIL-6R)^4-7^. All pathways activate cells expressing the signal-transducing glycoprotein 130 (gp130) which stimulate downstream JAK-STAT3 and MAPK signaling cascades, regulating proliferation, angiogenesis and apoptotic resistance^4-7^. Elevated pre-diagnostic plasma IL-6 protein levels have been associated with increased breast, colorectal and lung cancer risks^8-11^, highlighting this pathway as a target for cancer prevention.

IL-6 signaling can be pharmacologically modulated by inhibiting the IL-6 ligand (siltuximab and ziltivekimab) or antagonizing mbIL-6R and sIL-6R (sarilumab and tocilizumab). Although both inhibit classical and trans signaling, receptor antagonists act independently of plasma IL-6 levels eliciting potentially distinct biological effects. Findings from the landmark Canakinumab Anti-inflammatory Thrombosis Outcome Study (CANTOS) showed that inhibiting upstream cytokine interleukin-1B (IL-1B) reduced plasma IL-6 protein levels and, in secondary analyses, lung cancer incidence^12^. However, whether direct pharmacological inhibition of IL-6 or IL-6R signaling reduces cancer risk remains unknown.

When lacking evidence from randomized controlled trials (RCTs), analyses of human genetic data can provide an opportunity to investigate the potential causal relationship between IL-6 pathway activity and cancer risk^13, 14^. The random segregation and independent assortment of alleles at conception provides a random assignment process akin to RCTs minimizing susceptibility to confounding and reverse causation, thereby strengthening causal inference^13^.

Here, we leveraged Bayesian colocalization and *cis*-Mendelian randomization (MR) analyses to examine associations between genetically downregulated IL-6 and IL-6R signaling and the risk of 12 cancer types with established links to inflammation^15-21^ (**Figure 1; Supplementary Table 1; Supplementary Materials**). Genetic instruments for downregulated IL-6 and IL-6R signaling were constructed by colocalizing plasma IL-6 (N=78,664) and soluble IL-6 receptor (N=33,413) with plasma C-reactive protein (CRP) levels (N=575,531) using genetic data on common variants (MAF>1%) in or within 10kb from *IL6* and *IL6R* genes, respectively. Plasma CRP levels are directly perturbed by upstream IL-6 signaling pathways and can therefore serve as a biomarker of IL-6 pathway activity^22^. We used approximate bayes factor (ABF) colocalization with default priors, defining posterior probabilities of a shared (“colocalization”; PP_shared_) or distinct (PP_distinct_) causal variant >50%. When PP_distinct_>50%, we performed pairwise conditional colocalization (PWCoCo) to investigate evidence of shared causal signals across conditionally independent variants influencing both traits. To further contextualize our findings, we evaluated the effect of downregulated IL-6 signaling on coronary artery disease (CAD) using genome-wide association study (GWAS) data on 181,522 cases and 984,168 controls^23^. Findings from the randomized Phase III ZEUS trial recently found that ziltivekimab, a monoclonal antibody (mAb) targeting the IL-6 ligand, substantially reduced plasma IL-6 and CRP but did not significantly reduce major cardiovascular events (MACE) compared with placebo in individuals with atherosclerotic disease (ASCVD), chronic renal disease (CRD) and inflammation^24^.

**Figure 1:**
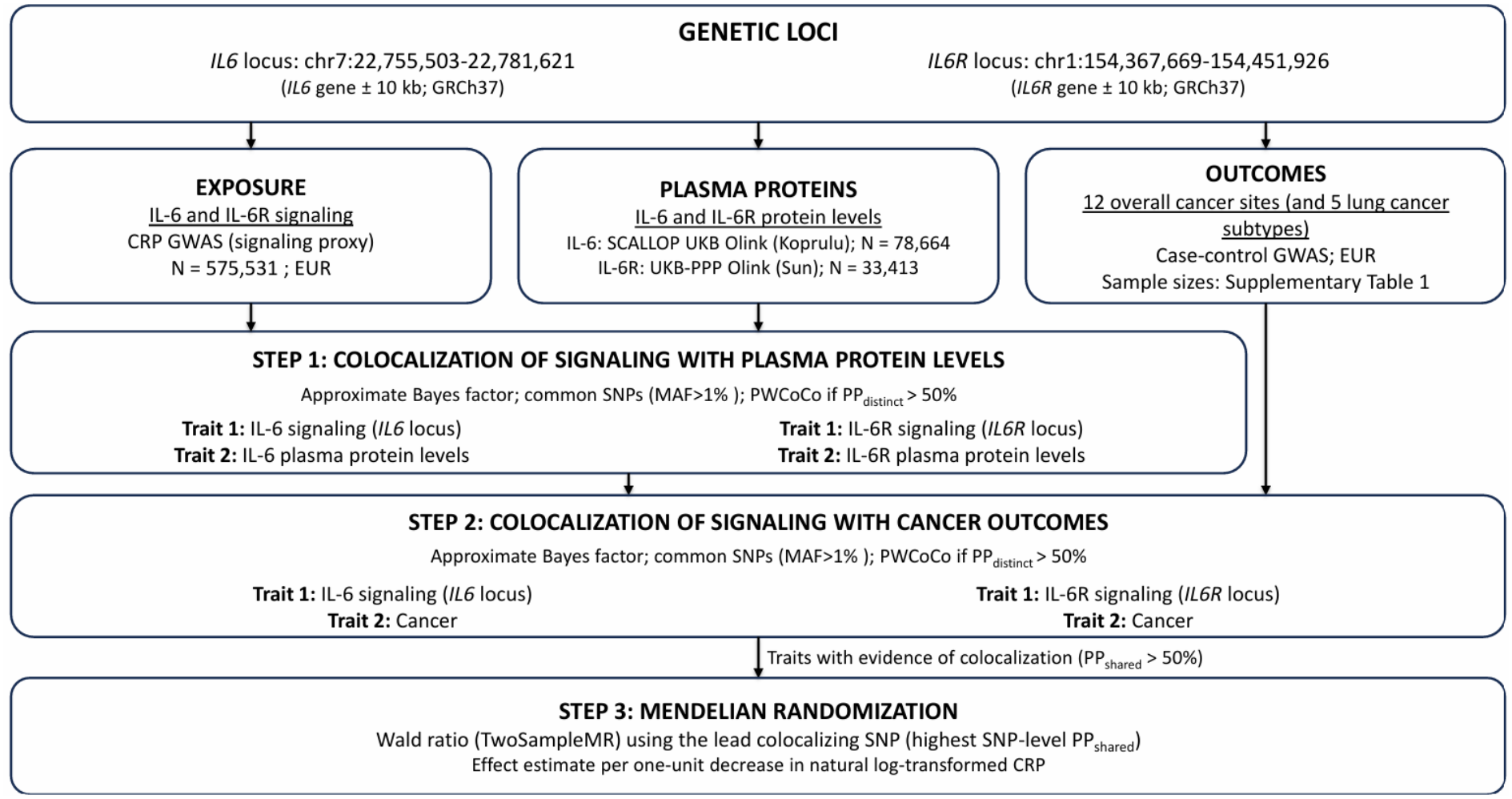
Overview of the study design. Abbreviations: CRP: C-reactive protein, EUR: European, GWAS: Genome-wide association study, SCALLOP: Systematic and combined analysis of Olink proteins, UKB-PPP: UK Biobank Pharma Proteomics Project, IL-6: Interleukin-6, IL-6R: Interleukin-6 receptor, MAF: Minor allele frequency, MR: Mendelian randomization, PP_distinct_ / PP_shared_: posterior probability of distinct / shared causal variants, PWCoCo: pairwise conditional and colocalization analysis, SNP: single nucleotide polymorphism

We found evidence of colocalization of plasma IL6 and CRP levels at the *IL6* locus (PP_shared_=100%; **Figure 2A**; **Supplementary Table 2A**), driven by a putative causal variant (rs1880241) located ∼7K base pairs upstream from the *IL6* transcription start site. This variant has been shown to influence *IL6* expression levels across several tissues and immune cell types^25^ and is enriched in regulatory chromatin states H3K27ac and H3K4me in HaploReg (version 4.2)^26^. At the *IL6R* locus, Bayesian colocalization supported distinct causal variants between soluble IL6 receptor and plasma CRP levels (PP_distinct_=100%). However, pairwise conditional colocalization identified a shared genetic signal between rs12730935 and rs4129267 at the *IL6R* locus (PP_shared_=100%; **Supplementary Tables 2A-B**). Both variants are in perfect linkage disequilibrium (LD, R^2^=1.00) with *IL6R* Asp358Ala (rs2228145) which increases IL-6R shedding, lowering membrane bound IL-6R and raising sIL-6R^27^. We also found no evidence to support either shared (PP_shared_=0.7%) or distinct (PP_distinct_=0.3%) causal variants between IL-6 signaling and CAD at this locus.

**Figure 2:**
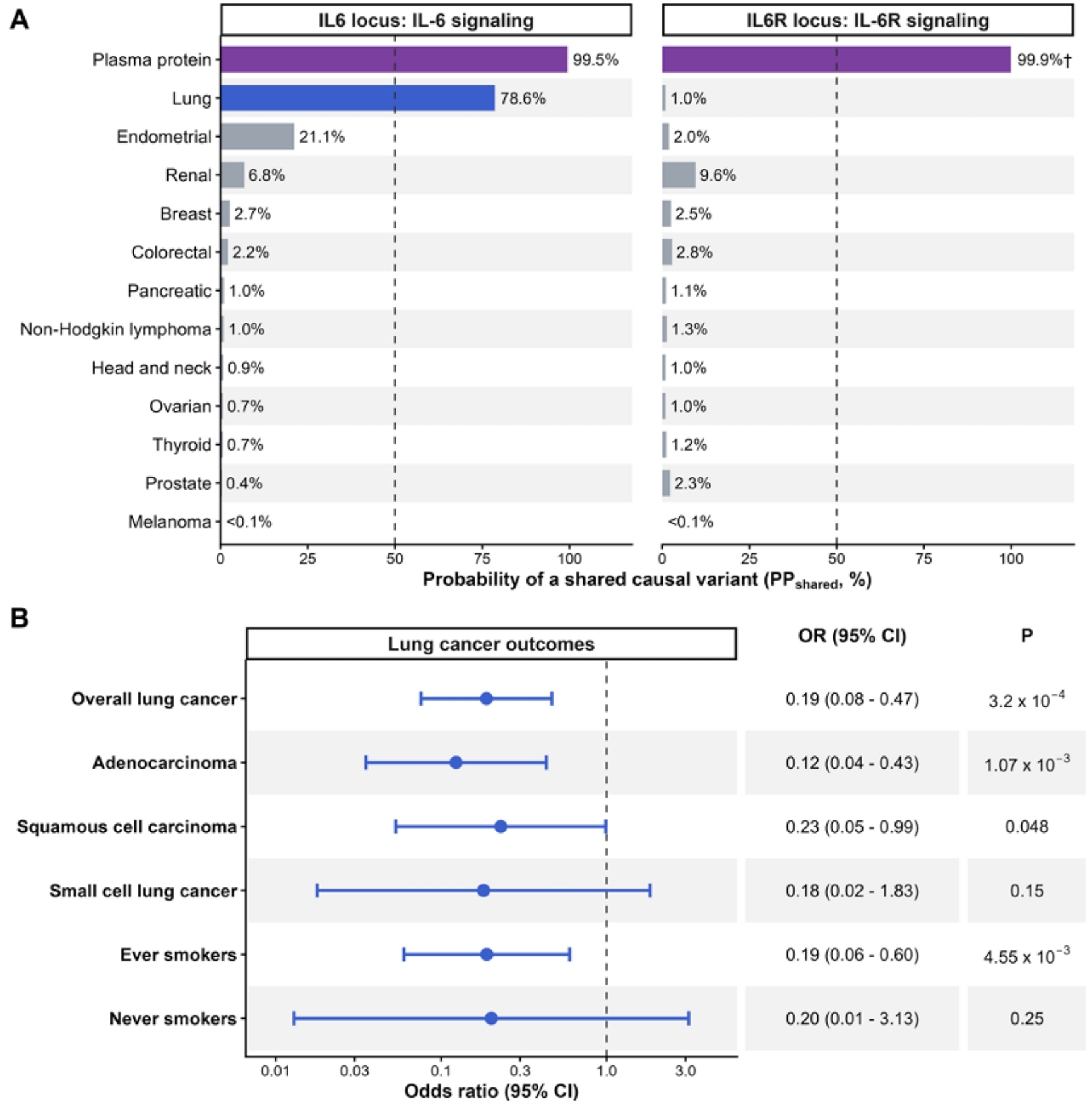
Colocalization of IL-6 and IL-6R signaling with plasma protein levels and cancer risk, and Mendelian randomization estimates for lung cancer. (A) Probability of a shared causal variant (PP_shared_) between CRP-based genetic proxies of IL-6 (*IL6* locus) or IL-6R (*IL6R* locus) signaling and plasma IL-6 or IL-6R protein levels (purple) and risk of 12 cancers (grey; blue where PP_shared_>50%). Analyses were restricted to each locus (gene ±10 kb) and used approximate Bayes factor colocalization with common variants (MAF>1%). † PP_shared_ for IL-6R protein is from conditional PWCoCo (rs12730935 vs rs4129267), used because ABF colocalization indicated distinct causal variants (PP_distinct_>50%). Dashed line indicates PP_shared_=50%. (B) Mendelian randomization (Wald ratio) estimates for the association of genetically predicted downregulated IL-6 signaling with overall lung cancer, and lung cancer subtypes stratified by histology and smoking status using the lead colocalizing variant rs1880241 as a single-variant instrument. Odds ratios (OR) are per 1-unit decrease in natural log-transformed CRP, a proxy for downregulated IL-6 signaling. Point estimates are ORs and bars are 95% confidence intervals. Abbreviations: CI = confidence interval; CRP = C-reactive protein; MAF = minor allele frequency; OR = odds ratio; PP_shared_ = posterior probability of a shared causal variant.

We next investigated colocalization between IL-6 and IL-6R signaling and 12 cancer types using large-scale cancer GWAS in 441,110 cases and up to 4,308,199 controls of European ancestry (**Figure 1; Supplementary Table 1**). Of all 24 pairwise analyses, evidence of colocalization was only observed between downregulated IL-6 signaling and lung cancer, with the shared signal driven by rs1880241 (PP_shared_=78.6%; **Figure 2A; Supplementary Table 3**). Subsequent *cis*-Mendelian randomization analysis using rs1880241 as a genetic instrument found strong evidence of a protective effect of downregulated IL-6 signaling on lung cancer risk (odds ratio (OR)=0.19; 95% confidence interval (CI)=0.08-0.47; P=3.20x10^-4^ per 1-unit decrease in natural log-transformed CRP) (**Figure 2B**; **Supplementary Table 4**).

When stratifying lung cancer findings by histology and smoking status, we found evidence for association for lung adenocarcinoma (OR=0.12; 95% CI=0.04-0.43; P=1.1x10^-3^; PP_shared_=61.9%) (**Figure 2B**; **Supplementary Tables 4-5**). However, there was little evidence of heterogeneity across analyses stratified by histology (Phet=0.82) or smoking (Phet=0.97), suggesting that stronger statistical evidence in specific subgroups reflects differences in statistical power (**Supplementary Table 6**).

Here, we developed genetic instruments for IL-6 and IL-6R signaling pathways and found evidence that downregulated IL-6 signaling may lower lung cancer risk. In contrast, we found no evidence of shared genetic signals between IL-6R signaling and lung cancer risk or between either IL6 signaling pathway with risk of any of the other 11 cancer types. Colocalization between each signaling instrument and their respective plasma protein levels, alongside the functional annotation of the lead variants, further supports the biological relevance of the instruments. Our findings are consistent with observational epidemiological studies that have found elevated pre-diagnostic plasma IL-6 levels are associated with increased lung cancer risk^8-11^, and extend evidence from the CANTOS trial that showed IL-1B signaling inhibition reduced lung cancer incidence^12^. Collectively, these results support further investigation of direct IL-6 pathway inhibition as a potential strategy for lung cancer interception and prevention.

Preclinical evidence supports a role for IL-6 signaling in lung cancer development. Among 15 human lung cancer cell lines, 53% expressed IL-6, and higher IL-6 expression associated with greater tumor cell proliferation in immunodeficient mice^28^. Targeting this pathway with anti-IL-6 mAbs has been shown to suppress tumor cell proliferation, impair angiogenesis and upregulate anti-tumor T-cell responses in lung cancer mouse models^29^. Furthermore, IL-6 mAbs have been shown to inhibit tumor growth in mice by downregulating JAK-STAT3 signaling^30^. Complementary *in vitro* evidence demonstrates that IL-6 mAbs disrupt lung cancer organoid formation and eliminate chemo-resistant organoids when combined with cisplatin^31^.

Although RCTs have not evaluated IL-6 pathway inhibition for primary cancer prevention, clinical studies are beginning to explore inflammation as a potential target, with the risks of long-term IL-6 inhibition, particularly infection, requiring careful consideration^32^. The phase II Can-Prevent-Lung trial (NCT04789681) is investigating whether IL-1B inhibition with canakinumab prevents progression to lung cancer in individuals with high-risk pulmonary nodules. Canakinumab did not improve outcomes when coupled with standard therapy in non-small cell lung cancer (CANOPY-A, CANOPY-1 and CANOPY-2), although these trials tested cancer patient survival, not prevention^33-35^. In cardiovascular disease, ZEUS (NCT05021835) found no reduction in MACE following IL-6 inhibition in individuals with ASCVD, CRD and inflammation^24^. We found no evidence of colocalization between IL-6 signaling and CAD at the *IL6* locus suggesting the effects of IL-6 signaling inhibition may differ across lung cancer and CAD outcomes. However, our analysis assessed CAD risk in the general population, whereas ZEUS evaluated MACE in patients with ASCVD, CRD and inflammation limiting direct comparison.

The lung’s specialized inflammatory environment, which balances rapid immune defense with tissue homeostasis^36^, may partly explain the relevance of IL-6 signaling in lung cancer development. This environment is shaped by specialized immune populations, including alveolar macrophages and lung-resident dendritic cells^37^, whose transition from a tolerogenic to inflammatory state is characterized by IL-1 and IL-6 secretion^37^. Aberrant activation of these cytokines can create an IL-6-rich environment that promotes lung tumorigenesis, further highlighting IL-6 as a critical therapeutic target to prevent lung carcinogenesis^38^.

The consistent protective point estimates across both ever- and never-smokers suggest that the association between genetically predicted IL-6 signaling and lung cancer risk may not be restricted to tobacco-related inflammation. This is consistent with emerging evidence that other environmental exposures may promote lung carcinogenesis through inflammatory mechanisms. For example, air pollution has been associated with *EGFR*-driven lung cancer, which is more common in never-smokers and is thought to be promoted by macrophage-derived IL-1B^39^. Given the rising incidence of lung cancer in non-smokers and the predominance of adenocarcinomas in this population^40^, our findings suggest that pharmacologically targeting IL-6 signaling could offer a prevention strategy in individuals at elevated risk of this subtype.

Crucially, our findings suggest an effect of downregulated IL6 signaling on risk of lung cancer, but not other tissues, mirroring findings from the CANTOS trial that showed canakinumab reduced risk of lung cancer, but not the other cancer endpoints evaluated^12^. The discrepancy between IL-6 signaling and IL-6R signaling may reflect distinct biological mechanisms captured by genetic variation in the ligand versus receptor. Specifically, variation affecting plasma IL-6 ligand availability may influence both classical and trans-signaling across multiple tissues, whereas IL-6R signaling may more greatly impact classical signaling, unless in the presence of excess IL-6^41^. Collectively, our findings offer human genetic evidence that pharmacological inhibition of IL-6 signaling may offer a potential interceptive strategy for lung cancer.

## Data Availability

The pancreatic cancer genome-wide association data were obtained from dbGaP (http://www.ncbi.nlm.nih.gov/gap) through accession number (dbGaP project #44073). All other GWAS data used in this study were obtained from publicly available resources including the GWAS Catalog (https://www.ebi.ac.uk/gwas/) and the IEU OpenGWAS Project (https://opengwas.io/).

https://www.ebi.ac.uk/gwas/

https://opengwas.io/

## Acknowledgements

We thank the participants and investigators of the genome-wide association studies whose summary statistics were used in this work.

## Author contributions

George Richenberg (Formal analysis, Methodology, Visualization, Writing – original draft, Writing – review & editing), Emmanouil Bouras (Data curation, Writing – review & editing), Panagiotis Zangas (Writing – review & editing), Marios K. Georgakis (Conceptualization, Writing – review & editing), Marc J. Gunter (Funding acquisition, Supervision, Writing – review & editing), James W. Yarmolinsky (Conceptualization, Data curation, Supervision, Writing – review & editing)

## References

1. Gabay C. Interleukin-6 and chronic inflammation. Arthritis Res Ther. 2006;8 Suppl 2(Suppl 2):S3.

2. Kumari N, Dwarakanath BS, Das A, Bhatt AN. Role of interleukin-6 in cancer progression and therapeutic resistance. Tumour Biol. 2016;37(9):11553–72.

3. Bent EH, Millan-Barea LR, Zhuang I, Goulet DR, Frose J, Hemann MT. Microenvironmental IL-6 inhibits anti-cancer immune responses generated by cytotoxic chemotherapy. Nat Commun. 2021;12(1):6218.

4. Scheller J, Rose-John S. Interleukin-6 and its receptor: from bench to bedside. Medical microbiology and immunology. 2006;195(4):173–83.

5. Rose-John S, Jenkins BJ, Garbers C, Moll JM, Scheller J. Targeting IL-6 trans-signalling: past, present and future prospects. Nat Rev Immunol. 2023;23(10):666–81.

6. Rincon M. Interleukin-6: from an inflammatory marker to a target for inflammatory diseases. Trends Immunol. 2012;33(11):571–7.

7. Hirano T. Interleukin 6 and its receptor: ten years later. Int Rev Immunol. 1998;16(3-4):249–84.

8. Heikkila K, Harris R, Lowe G, Rumley A, Yarnell J, Gallacher J, et al. Associations of circulating C-reactive protein and interleukin-6 with cancer risk: findings from two prospective cohorts and a meta-analysis. Cancer Causes Control. 2009;20(1):15–26.

9. Zarogoulidis P, Yarmus L, Darwiche K, Walter R, Huang H, Li Z, et al. Interleukin-6 cytokine: a multifunctional glycoprotein for cancer. Immunome Res. 2013;9(62):16535.

10. Pine SR, Mechanic LE, Enewold L, Chaturvedi AK, Katki HA, Zheng YL, et al. Increased levels of circulating interleukin 6, interleukin 8, C-reactive protein, and risk of lung cancer. J Natl Cancer Inst. 2011;103(14):1112–22.

11. Brenner DR, Fanidi A, Grankvist K, Muller DC, Brennan P, Manjer J, et al. Inflammatory Cytokines and Lung Cancer Risk in 3 Prospective Studies. Am J Epidemiol. 2017;185(2):86–95.

12. Ridker PM, MacFadyen JG, Thuren T, Everett BM, Libby P, Glynn RJ, et al. Effect of interleukin-1beta inhibition with canakinumab on incident lung cancer in patients with atherosclerosis: exploratory results from a randomised, double-blind, placebo-controlled trial. Lancet. 2017;390(10105):1833–42.

13. Sanderson E, Glymour MM, Holmes MV, Kang H, Morrison J, Munafo MR, et al. Mendelian randomization. Nat Rev Methods Primers. 2022;2.

14. Gill D, Georgakis MK, Walker VM, Schmidt AF, Gkatzionis A, Freitag DF, et al. Mendelian randomization for studying the effects of perturbing drug targets. Wellcome Open Res. 2021;6:16.

15. Greten FR, Grivennikov SI. Inflammation and Cancer: Triggers, Mechanisms, and Consequences. Immunity. 2019;51(1):27–41.

16. Hanahan D. Hallmarks of Cancer: New Dimensions. Cancer Discov. 2022;12(1):31–46.

17. Briukhovetska D, Dorr J, Endres S, Libby P, Dinarello CA, Kobold S. Interleukins in cancer: from biology to therapy. Nat Rev Cancer. 2021;21(8):481–99.

18. Johnson DE, O’Keefe RA, Grandis JR. Targeting the IL-6/JAK/STAT3 signalling axis in cancer. Nat Rev Clin Oncol. 2018;15(4):234–48.

19. Makgoeng SB, Bolanos RS, Jeon CY, Weiss RE, Arah OA, Breen EC, et al. Markers of Immune Activation and Inflammation, and Non-Hodgkin Lymphoma: A Meta-Analysis of Prospective Studies. JNCI Cancer Spectr. 2018;2(4):pky082.

20. Zheng HT, Lou MWC, Dugue PA, Lynch BM. Circulating inflammatory markers and risk of endometrial cancer: A systematic review and meta-analysis. Cancer Epidemiol. 2024;93:102662.

21. Guarino V, Castellone MD, Avilla E, Melillo RM. Thyroid cancer and inflammation. Mol Cell Endocrinol. 2010;321(1):94–102.

22. Karhunen V, Woolf B, Bhatnagar P, Gill D, Burgess S. Integrating genetic data with biological insight: A practical guide to cis-Mendelian randomization. Am J Hum Genet. 2026;113(5):900–14.

23. Aragam KG, Jiang T, Goel A, Kanoni S, Wolford BN, Atri DS, et al. Discovery and systematic characterization of risk variants and genes for coronary artery disease in over a million participants. Nat Genet. 2022;54(12):1803–15.

24. Novo Nordisk AS. ZEUS: A research study to look at how ziltivekimab works compared to placebo in people with cardiovascular disease, chronic kidney disease and inflammation (NCT05021835) [updated 2026/10/21. Available from: https://clinicaltrials.gov/study/NCT05021835.

25. Zhang L, Omarov M, Xu L, deGoma E, Natarajan P, Georgakis MK. IL6 genetic perturbation mimicking IL-6 inhibition is associated with lower cardiometabolic risk. Nat Cardiovasc Res. 2025;4(9):1172–86.

26. Ward LD, Kellis M. HaploReg: a resource for exploring chromatin states, conservation, and regulatory motif alterations within sets of genetically linked variants. Nucleic Acids Res. 2012;40(Database issue):D930–4.

27. Garbers C, Monhasery N, Aparicio-Siegmund S, Lokau J, Baran P, Nowell MA, et al. The interleukin-6 receptor Asp358Ala single nucleotide polymorphism rs2228145 confers increased proteolytic conversion rates by ADAM proteases. Biochim Biophys Acta. 2014;1842(9):1485–94.

28. Yamaji H, Iizasa T, Koh E, Suzuki M, Otsuji M, Chang H, et al. Correlation between interleukin 6 production and tumor proliferation in non-small cell lung cancer. Cancer Immunol Immunother. 2004;53(9):786–92.

29. Caetano MS, Zhang H, Cumpian AM, Gong L, Unver N, Ostrin EJ, et al. IL6 Blockade Reprograms the Lung Tumor Microenvironment to Limit the Development and Progression of K-ras-Mutant Lung Cancer. Cancer Res. 2016;76(11):3189–99.

30. Song L, Rawal B, Nemeth JA, Haura EB. JAK1 activates STAT3 activity in non-small-cell lung cancer cells and IL-6 neutralizing antibodies can suppress JAK1-STAT3 signaling. Mol Cancer Ther. 2011;10(3):481–94.

31. Ogawa H, Koyanagi-Aoi M, Otani K, Zen Y, Maniwa Y, Aoi T. Interleukin-6 blockade attenuates lung cancer tissue construction integrated by cancer stem cells. Sci Rep. 2017;7(1):12317.

32. Ridker PM, Lincoff AM, Marx N, Navar AM, Sattar N, Tuttle KR, et al. Interleukin-6 Inhibition with Ziltivekimab for Atherosclerotic Disease. N Engl J Med. 2026.

33. Garon EB, Lu S, Goto Y, De Marchi P, Paz-Ares L, Spigel DR, et al. Canakinumab as Adjuvant Therapy in Patients With Completely Resected Non-Small-Cell Lung Cancer: Results From the CANOPY-A Double-Blind, Randomized Clinical Trial. J Clin Oncol. 2024;42(2):180–91.

34. Tan DSW, Felip E, de Castro G, Solomon BJ, Greystoke A, Cho BC, et al. Canakinumab Versus Placebo in Combination With First-Line Pembrolizumab Plus Chemotherapy for Advanced Non-Small-Cell Lung Cancer: Results From the CANOPY-1 Trial. J Clin Oncol. 2024;42(2):192–204.

35. Paz-Ares L, Goto Y, Wan-Teck Lim D, Halmos B, Chul Cho B, Cobo M, et al. Canakinumab in combination with docetaxel compared with docetaxel alone for the treatment of advanced non-small cell lung cancer following platinum-based doublet chemotherapy and immunotherapy (CANOPY-2): A multicenter, randomized, double-blind, phase 3 trial. Lung Cancer. 2024;189:107451.

36. Moldoveanu B, Otmishi P, Jani P, Walker J, Sarmiento X, Guardiola J, et al. Inflammatory mechanisms in the lung. Journal of inflammation research. 2009;2:1–11.

37. Kopf M, Schneider C, Nobs SP. The development and function of lung-resident macrophages and dendritic cells. Nat Immunol. 2015;16(1):36–44.

38. Soler MF, Abaurrea A, Azcoaga P, Araujo AM, Caffarel MM. New perspectives in cancer immunotherapy: targeting IL-6 cytokine family. J Immunother Cancer. 2023;11(11).

39. Hill W, Lim EL, Weeden CE, Lee C, Augustine M, Chen K, et al. Lung adenocarcinoma promotion by air pollutants. Nature. 2023;616(7955):159–67.

40. Caswell DR, Hiley C, Murphy C, Bao LC, Swanton C. Lung cancer in never smokers: from early detection to prevention. Trends Cancer. 2026;12(4):310–9.

41. Cupido AJ, Asselbergs FW, Natarajan P, Group CIW, Ridker PM, Hovingh GK, et al. Dissecting the IL-6 pathway in cardiometabolic disease: A Mendelian randomization study on both IL6 and IL6R. Br J Clin Pharmacol. 2022;88(6):2875–84.

