## Supplementary Materials for "Genetic perturbation of interleukin-6 signaling pathways and cancer risk"


### 1. Colocalization

#### 1.1 Data preparation

Analyses were restricted to the *IL6* and *IL6R* loci (gene ±10 kb, GRCh37). Genome build was verified for every dataset and datasets not on GRCh37 were lifted over using the UCSC hg38ToHg19 chain file with the liftOver function in the R package rtracklayer (version 1.70.1). For each pair of datasets (CRP signaling vs plasma protein, or vs cancer outcome), we removed duplicated and rare (MAF<1%) variants, as well as variants with missing effect size, standard error, p-value and non-biallelic SNPs. GWAS data across pairwise traits were then matched by variant chromosome and position and the beta coefficients were harmonized to refer to the same effect allele. Palindromic variants whose strand could not be inferred were excluded. All analyses were run in R (version 4.5.2).

#### 1.2 Standard Bayesian colocalization

Colocalization assesses whether two traits share a causal genetic signal at a locus, helping to distinguish a shared causal variant from distinct signals that co-occur through linkage disequilibrium (LD)[1]. We used the approximate Bayes factor method which assumes at most one causal variant per trait in the region[1]. Colocalization analyses were conducted using the coloc R package (version 5.2.3) with default priors: $p_1=1x10^{-4}$ (a variant is associated with trait 1 only), $p_2=1x10^{-4}$ (a variant is associated with trait 2 only) and $p_{12}=1x10^{-5}$ (a variant is associated with both traits)[1]. Posterior probabilities were estimated for five mutually exclusive hypotheses[1]. These were: (1) PP.H0 (neither trait has a genetic association in the locus), PP.H1 (only one trait has a genetic association in the locus), PP.H2 (only the other trait has a genetic association in the locus), PP.H3 [$PP_{distinct}$] (both traits have a genetic association in the locus but they are distinct), PP.H4 [$PP_{shared}$] (both traits have a genetic association in the locus and they are shared)[1].

#### 1.3 Pairwise conditional and colocalization analysis (PWCoCo)

Where $PP_{distinct}$ exceeded 50%, we used PWCoCo to test for a shared signal among multiple independent signals[2]. PWCoCo relaxes the single-causal-variant assumption by combining GCTA-COJO conditional analysis, which identifies conditionally independent signals for each trait, with colocalization of each pair of conditioned signals[2]. LD was estimated from a UK Biobank 10,000-participant reference panel (GRCh37) of White

British ancestry. Independent signals were defined at $P<5x10^{-8}$ in both traits, with MAF>1% and the priors above.

### 2. Mendelian randomization

#### 2.1 Instrument and assumptions

We used two-sample Mendelian randomization to examine potentially causal associations between a genetically predicted exposure (genetically downregulated IL-6 signaling) and an outcome (cancer risk)[3]. We estimated MR effects only for cancer outcomes with evidence of colocalization ($PP_{shared}>50\%$). MR analyses were performed using the TwoSampleMR R package (version 0.7.7)[4]. MR uses germline variants as instrumental variables to proxy an exposure if they satisfy three core assumptions: (1) Relevance: Genetic variants used as instrumental variables are robustly associated with the exposure (CRP-proxied IL-6 signaling), (2) Independence: The association between the genetic variants and outcome is not confounded, (3) Exclusion restriction: Genetic variants influence the outcome (cancer risk) only through the exposure rather than through alternative pathways (horizontal pleiotropy)[5].

We assessed our single-variant instrument strength using the F-statistic[6], calculated as:

$$F-statistic = \frac{Beta^2}{Std.Err^2}$$

where *Beta* and *Std.Err* represent the genetic association estimate and its standard error for the exposure, respectively. F-statistics greater than 10 met the relevance assumption of MR and were considered indicative of adequate instrument strength[6]. The F-statistic for rs1880241 was 158.8.

#### 2.2 Wald ratio estimation

With a single variant, the MR effect between the exposure and outcome was estimated using the Wald ratio[3]:

$$\beta_{Wald} = \frac{\beta_{outcome}}{\beta_{exposure}}$$

Where $\beta_{outcome}$ is the log odds of cancer per CRP-raising allele and $\beta_{exposure}$ is the change in standardized CRP per CRP-raising allele. Standard errors for the Wald ratio estimates were calculated using the delta method[7]. Estimates were multiplied by -1 to represent a one-unit decrease in CRP-proxied IL-6 signaling and exponentiated to odds ratios with 95% confidence intervals.

**References**


1. Giambartolomei C, Vukcevic D, Schadt EE, Franke L, Hingorani AD, Wallace C, et al. Bayesian test for colocalisation between pairs of genetic association studies using summary statistics. PLoS Genet. 2014;10(5):e1004383.
2. Robinson JW, Hemani G, Babaei MS, Huang Y, Baird DA, Tsai EA, et al. An efficient and robust tool for colocalisation: Pair-wise Conditional and Colocalisation (PWCoCo): bioRxiv; 2022.
3. Sanderson E, Glymour MM, Holmes MV, Kang H, Morrison J, Munafo MR, et al. Mendelian randomization. Nat Rev Methods Primers. 2022;2.
4. Hemani G, Zheng J, Elsworth B, Wade KH, Haberland V, Baird D, et al. The MR-Base platform supports systematic causal inference across the human phenome. Elife. 2018;7.
5. Burgess S, Davey Smith G, Davies NM, Dudbridge F, Gill D, Glymour MM, et al. Guidelines for performing Mendelian randomization investigations: update for summer 2023. Wellcome Open Res. 2019;4:186.
6. Davies NM, Holmes MV, Davey Smith G. Reading Mendelian randomisation studies: a guide, glossary, and checklist for clinicians. BMJ. 2018;362:k601.
7. Thomas DC, Lawlor DA, Thompson JR. Re: Estimation of bias in nongenetic observational studies using "Mendelian triangulation" by Bautista et al. Ann Epidemiol. 2007;17(7):511–3.
